# A mean-field representation of mobility-driven actor-based epidemics

**DOI:** 10.64898/2026.12.21.26371106

**Authors:** Matthijs Romeijnders, Lotte Weedage, Remco van der Hofstad, Nelly Litvak, Debabrata Panja, Michiel van Boven

**Author notes:** joint first authors (Matthijs Romeijnders, Lotte Weedage). joint last authors (Debabrata Panja, Michiel van Boven). **Author for correspondence:** Michiel van Boven.

## Abstract

Human mobility drives the spatial spread of infectious diseases by bringing residents of different places into contact. Actor-based models (ABMs) represent mobility explicitly on an individual basis but are computationally costly. Metapopulation models (MPMs) are efficient as they are formulated in terms of aggregate quantities, but how they relate to ABMs is not well understood. Here, treating municipalities as the fundamental units of residency, we derive a mean-field model (MFM) from a mobility-driven ABM, and compare the MFM with classical MPMs. The derivation identifies three types of contact in each municipality: resident-resident contacts, resident-visitor contacts, and contacts between two visitors at a shared destination. MPMs often omit the third type, which the MFM captures with a single additional term. We compare both models with the ABM for a novel respiratory pathogen in highly efficient simulations covering the Dutch population at 1:1 scale (16.8 million individuals). We seed epidemics in three municipalities that differ in size and connectivity and follow their dynamics in time. On day 25, the MPM underestimates national cumulative incidence by more than 50% relative to the ABM, and also underestimates the range of spatial spread. In contrast, the MFM closely reproduces both epidemic growth and spatial spread across seed municipalities. These results establish a link between MPMs, MFMs and ABMs, and offer a practical route to efficient infectious-disease simulation that accounts for real-world mobility.

## Introduction

Mathematical models have shaped our understanding of how infectious diseases spread through populations. Compartmental models describe transmission in terms of a small number of compartments, but typically assume that individuals mix homogeneously. Spatial structure can be added to these models by dividing the population into subpopulations that are connected by mobility. In a seminal paper, Sattenspiel and Dietz formulated a spatially structured epidemic model in which contacts between individuals from different regions result from an explicit description of mobility [1]. In their model, residents of one region spend part of their time in other regions, where they mix with everyone present, both residents and visitors. Another starting point to mobility-driven infectious disease modelling draws its inspiration from ecological models of populations, with exchange of infections specified by a dispersal term [2, 3].

Actor-based models (ABMs), on the other hand, simulate individuals and their movements explicitly. This allows contacts to depend on where individuals come in contact, and on demographic characteristics and contact patterns [4–6]. However, ABMs can be computationally demanding and require substantial effort to develop and calibrate [4]. This has motivated aggregate representations that retain the transmission processes of ABMs while reducing their computational demands. Of note, aggregation can alter epidemic dynamics by removing local contact structure and correlations between mobility and transmission [7].

Aggregate models can differ in which contacts they retain. Mixing at a destination generates resident-resident, resident-visitor and visitor-visitor contacts. Several models include all three types [1, 8–10], whereas others omit visitor-visitor contacts [3, 11–13]. These contacts involve both individuals being away from home and therefore contribute terms that are second order in mobility fractions [12]. However, they connect residents of different regions even without direct travel between their home regions. Their omission may therefore affect spatial spread as well as overall transmission.

Here we assess these effects by deriving the mean-field representation of a mobility-driven ABM and comparing it with a reduced model that omits visitor-visitor contacts. We call these the mean-field model (MFM) and metapopulation model (MPM), respectively. For a novel respiratory pathogen with characteristics based on influenza A or SARS-CoV-2, we compare their epidemic growth and spatial spread with those of the ABM under the same mobility and mixing assumptions.

## Methods

We derive the MFM ordinary differential equations corresponding to a mobility-driven ABM, assuming hourly time-resolution. For readability, the equations below leave out the demographic groups, mixing matrices and daily activity cycle. These factors are included in the worked example below (see Results). Details of the model, derivations, and implementation are given in SI A.

Every hour in the ABM, the infection pressure in a municipality is calculated from the infectious individuals present in that municipality, including both residents and visitors. In the mean-field model, individuals are classified according to their infection status and municipality of residence. To express the local infection pressure in terms of these variables, we introduce a time-dependent mobility matrix *M* (*t*). Its entries *M*_*i*→*j*_ (*t*) give the number of residents of municipality *i* ∈ ℳ who are present in municipality *j* ∈ ℳ at hour *t*. We normalise these counts in two ways. The fraction of residents of *i* who are present in *j* is *m*_*i*→*j*_ (*t*), and the fraction of individuals present in *j* who reside in *i* is *w*_*i*→*j*_ (*t*). Hence, we have

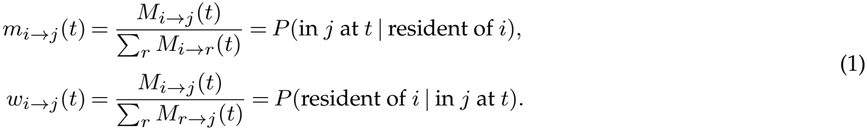

Hence, the probability of a susceptible resident of *i* coming in contact with an infectious resident of *k* in *j* is 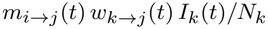. Here *N*_*k*_ is the (fixed) number of residents of *k*, and *I*_*k*_ (*t*) is the infectious population of *k*. Using the above notation, and using β as the transmission rate parameter, the differential equations for susceptibles in the MFM are given by (see SI A)

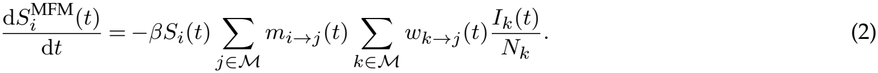

Next, separating resident-resident, resident-visitor and visitor-visitor contacts, we can rewrite Eq. (2) as [Eq. (SI.12) in SI A]

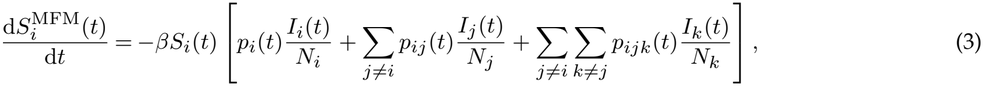

where

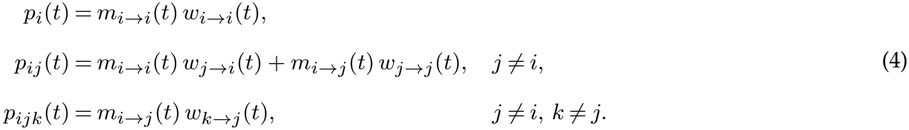

For a susceptible resident of *i*, these are the probabilities of contact with another resident of *i* while in *i* (*p*_*i*_), with a resident of *j* while either actor visits the other’s municipality (*p*_*ij*_), and with a resident of *k* while both actors simultaneously visit *j* (*p*_*ijk*_). Note that the last case includes *k=i*, corresponding to contacts between residents of the same municipality while visiting another municipality. Note further that the MFM includes all three terms of Eq. (3), while the MPM retains only the first two terms. When evaluated at the same epidemiological state, the models therefore differ only by the visitor-visitor transmission route.

To compare the MFM and MPM with the ABM, we construct both aggregate models using the same mobility patterns and epidemiological parameters as the ABM. The mobility probabilities and contact probabilities defined above are calculated from the ABM’s hourly population movements. We use the EBSTN framework [14] to simulate the start of an epidemic at hourly time resolution in the Netherlands. In short, the ABM represents 16.8 million actors across 355 municipalities and 11 demographic groups, matching the national and municipal demographic composition. Actors move between municipalities according to weekly schedules informed by empirical data. Each hour, actors present in the same municipality draw contacts using mixing matrices for household, school, work and other settings [15, 16]. The MFM and MPM use the average of these matrices (SI A.5). Transmission on the resulting dynamic contact network follows an SEIR model, with an infection probability of 0.135 per contact and exponentially distributed latent and infectious periods with means of 2 and 5 days, respectively. Each simulation is seeded with five exposed adults randomly selected from specified demographic groups in the seed municipality. For each corresponding run, the same individuals determine the initial conditions in all three models, with their counts converted to group-specific fractions in the aggregate models. Further details on how the models are constructed are described in SI A.

In a purely deterministic model, arbitrarily small fractions of infectious individuals can seed outbreaks in other municipalities. This so-called attofox effect can distort the timing and spatial spread of infection by allowing introductions involving far less than one individual [17]. We therefore implement the MFM and MPM as hybrid stochastic-deterministic models. For each municipality and hourly time step, we calculate the expected numbers of transitions from susceptible to exposed, exposed to infectious, and infectious to recovered. Each transition with an expected count below one is sampled from a Poisson distribution. Otherwise, it follows the deterministic model. Further implementation details are given in SI A.5.

## Results

We simulated the start of an epidemic in the Netherlands for 40 days with the ABM [6, 14], the corresponding MFM and the corresponding MPM, after seeding five randomly selected adult residents of Amsterdam, Heemstede or Sluis (SI A.4). These three municipalities provide large differences in initial conditions: Amsterdam is the most populous municipality, Heemstede is smaller but situated between large cities (Amsterdam, Rotterdam, The Hague), and Sluis has a low population and is poorly connected to the rest of the country. The MFM follows the ABM closely under all three initial conditions, whereas the MPM consistently underestimates the growth rate (Fig. 1, top and middle rows). Individual ABM runs vary considerably (insets). The MFM also matches how the initially localised epidemic homogenises over time across the country, quantified by the normalised entropy of the cumulative incidence across municipalities (Fig. 1, bottom row). With *Z*_*i*,·_(*t*) the number of residents of *i* infected so far and 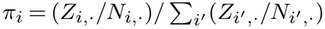the entropy 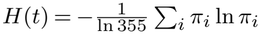 runs from 0 (all cases in one municipality) to 1 (the same cumulative incidence everywhere), plotted as 1 − *H*(*t*). The entropy of the MFM stays near that of the ABM for all three seed municipalities. This is not the case for the MPM, especially in the case of the poorly connected seed municipality of Sluis. Figure 2 displays the cumulative incidence per municipality in the ABM after 25 days [panels (a, d, g)], together with the absolute deviations of the MFM and the MPM from it. The deviations of the MFM are small throughout and exhibit no clear spatial structure [panels (b, e, h)]. By contrast, the MPM deviates substantially from the ABM in nearly every municipality [panels (c, f, i)]. Following introduction in Amsterdam and Heemstede, these deviations are strongest near the seed municipality.

**Figure 1:**
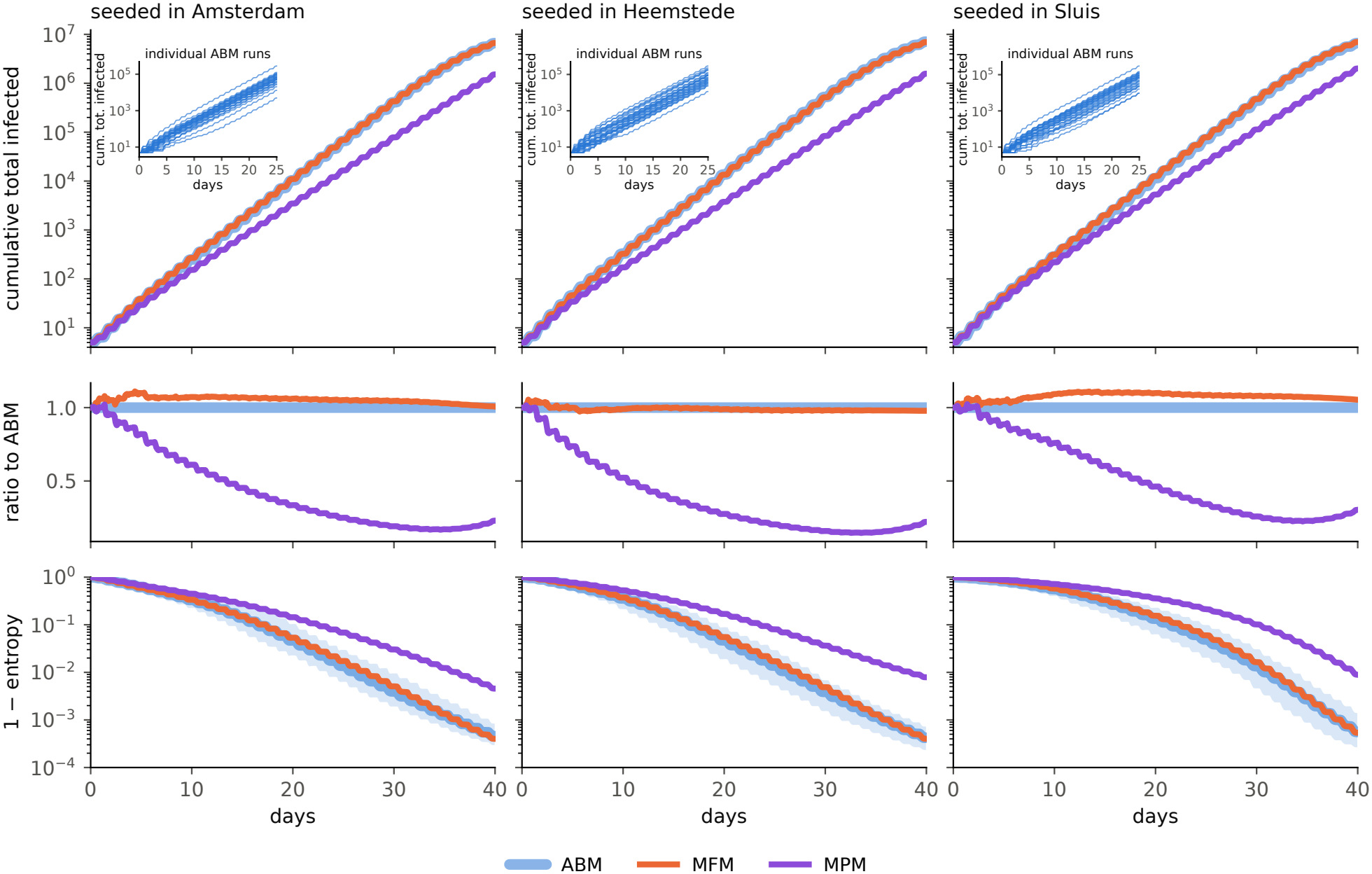
Epidemic growth and entropy in the ABM, MFM and MPM. In the top row, cumulative national infections after seeding in Amsterdam (left), Heemstede (middle) and Sluis (right). Insets show individual ABM runs. Ratios of the cumulative national infections in the ODE model runs to the ABM are shown in the middle row. The normalised entropy of cumulative incidence across municipalities is shown in the bottom row. The blue shaded band spans the 5th to 95th percentile for the ABM. ABM results are averaged over 100 ABM simulations spread over 5 mobility networks per seed municipality. MFM and MPM results are averaged over 300 simulations per seed municipality.

**Figure 2:**
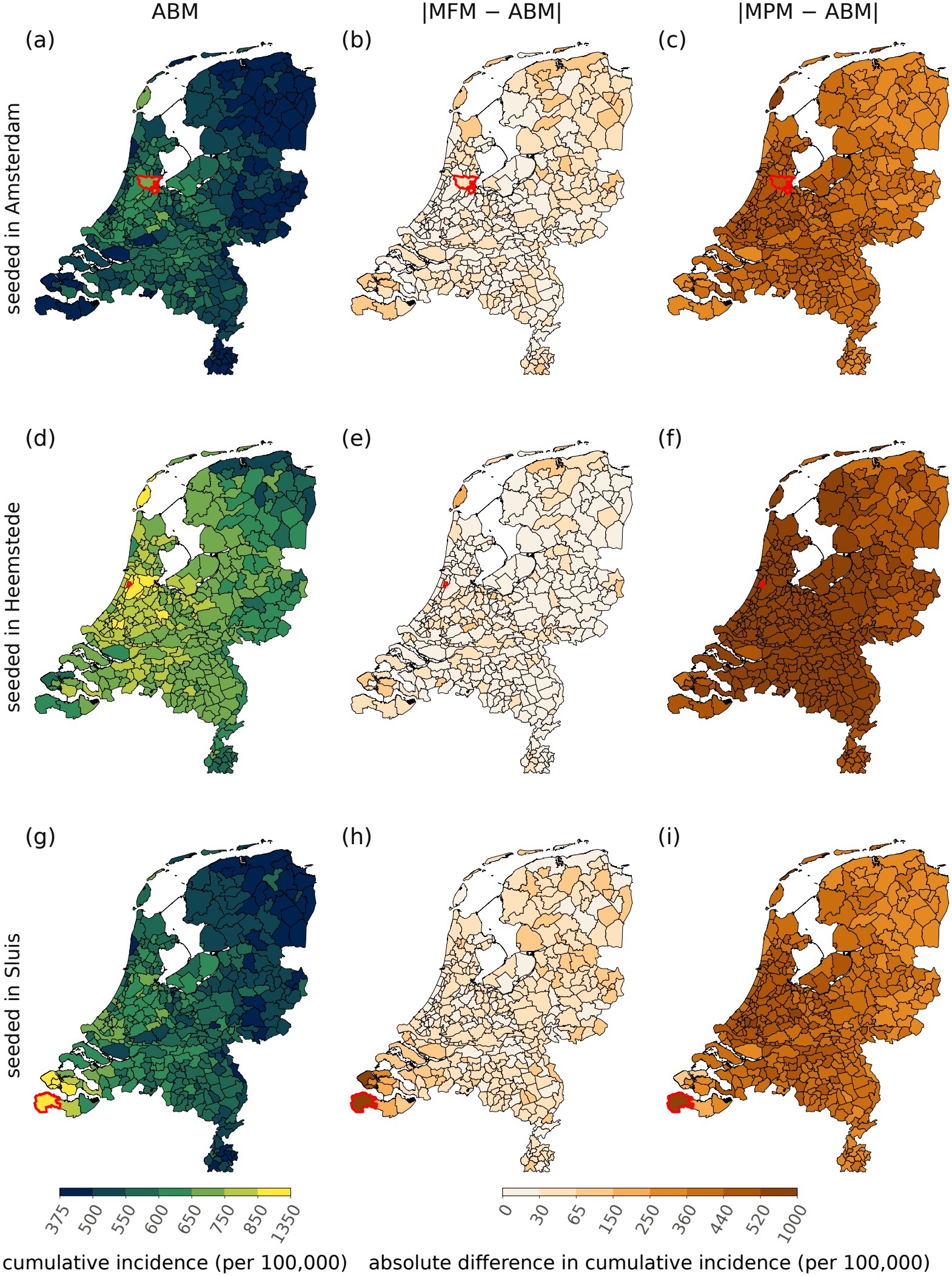
Differences of the MFM and MPM with the ABM in spatial spread of cumulative incidence on day 25. Cumulative incidence per 100,000 residents on day 25 in the ABM on the left column, and the absolute difference from ABM for the MFM and the MPM in the middle and right columns, respectively. The seed municipality is outlined in red.

Finally, the MFM also closely follows the corresponding ABM when mixing occurs at a coarser scale of the 25 safety regions in the Netherlands, or when all actors belong to a single demographic group. In all cases the MPM continues to underestimate cumulative infections (Figures SI.1-SI.4).

## Discussion

We show that the MFM closely reproduces the ABM’s epidemic growth and spatial spread, whereas the MPM systematically underestimates both. The key difference is that the MFM includes visitor–visitor contacts connecting residents through shared destinations. Although some models include these contacts [1, 8–10], others do not [3, 11–13], and their impact had not been examined before. Using the Netherlands as a use case, about 40% of contacts occur outside the municipality of residence, implying a visitor–visitor fraction of 0.40^2^= 16% under the assumption of independence. Yet, omitting the visitor-visitor contacts substantially alters epidemic dynamics: second-order mobility effects need not have negligible epidemiological consequences. This finding persists at coarser spatial resolution and without demographic heterogeneity (Figures SI.1–SI.4). Since including the visitor–visitor contact term directly links individual mobility to aggregate dynamics at negligible computational cost, we therefore recommend its default inclusion in mobility-driven epidemic models.

A natural question is whether the MPM can be reconciled with the ABM by artificially increasing the transmission rate to compensate for the omitted contacts. In sensitivity analyses, rescaling *β* such that the MPM matched national epidemic growth in the ABM reproduced the total number of infections early in the epidemic, but spatial spread remained far more limited than in the ABM and MFM (see SI D). Such artificial rescaling thus compensates for the lost transmission events but not for the lost spatial range of transmission. This has implications for statistical inference. For instance, if we would fit a model to national incidence, flexible transmission or coupling parameters may absorb the omitted transmission route, so that an apparently satisfactory fit conceals incorrect transmission pathways, and could compromise forward predictions or counterfactual intervention assessments.

## Data Availability

All input data used in this study are publicly available from the sources cited in the Supplementary Information. The code of the ABM, the MFM and the MPM will be archived on Zenodo upon publication. The simulation results underlying the figures will be made available in the same archive upon publication.

## Authors’ Contributions

All authors conceived the study. LW, NV and DP developed the methodology and performed calculations. MCR built the computational models and performed simulations. DP and MvB checked calculations. MCR, DP, and MvB wrote the manuscript. All authors approved the final version.

## Supplementary Information

### SI A: Mean-field approximation of the ABM

Here we derive a deterministic mean-field approximation of a mobility-driven actor-based model (ABM). Our goal is not to reproduce all details of a complex stratified ABM that includes age structure and distinguishes between settings (e.g., household, school, work), but rather to isolate the essential mechanisms through which mobility generates transmission between municipalities. We therefore consider a simplified model in which actors are characterised by (i) a home municipality; (ii) a current municipality determined by a mobility process; and (iii) an epidemiological state. Hence, we omit demographic structure, behavioural heterogeneity, and systematic within-day differences in activity.

A key feature of the ABM is that disease transmission depends on where actors are currently located, whereas epidemiological quantities are often tracked according to where actors reside. To make this distinction, we introduce two indexing schemes. Quantities indexed by an actor’s current location are denoted by the superscript ARE, whereas quantities indexed by home municipality are denoted by the superscript LIVE. For example, 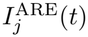 denotes the number of infectious actors currently present in municipality *j* at time *t*, while 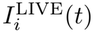 denotes the number of infectious residents of municipality *i* at time *t*. In the main text all quantities are indexed by home municipality and the superscript LIVE is not written. Let ℳ denote the set of municipalities. We assume that, at time *t*, an actor currently present in municipality *j* ∈ ℳ experiences a force of infection given by

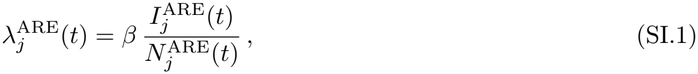

where *β* is the transmission rate (assumed to be constant), 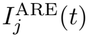 is the number of infectious actors present in municipality *j* at time *t*, and 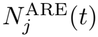 is the total number of actors currently present in *j*. Notice that this formulation assumes homogeneous mixing within municipalities conditional on current location. Now the task at hand is to rewrite the epidemic dynamics entirely in terms of LIVE quantities and show how the resulting mean-field equations naturally decompose into distinct mobility-mediated transmission pathways. In a final step, we then relate the resulting mean-field model (MFM) to a classic metapopulation model (MPM).

#### A.1 From ARE to LIVE

The force of infection in (SI.1) is written in terms of ARE counts, but the quantities we want to track and report are LIVE counts: how many residents of each municipality are susceptible, infectious, and so on. Define the mobility matrix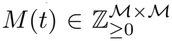 with elements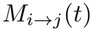 the number of residents of municipality *i* ∈ ℳ that are in municipality *j* ∈ ℳ at time *t*. The diagonal elements of the mobility matrix are given by

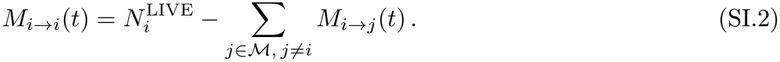

Throughout we assume that the population sizes of all municipalities remain constant. Hence, *N*_*i*_^LIVE^ does not depend on *t*. Next, the link between the ARE and LIVE quantities is the row-normalised mobility matrix

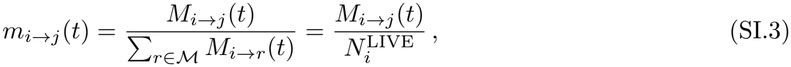

which defines the probability that a resident of *i* is present in municipality *j* at time *t*. The decomposition from ARE to LIVE then (proportionately) proceeds as follows:

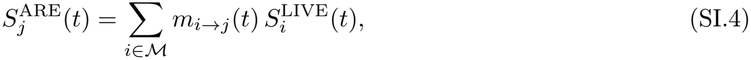

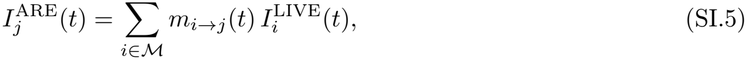

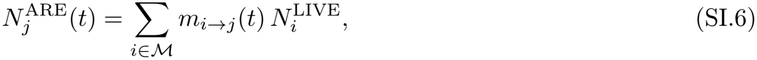

and the susceptible residents of *i* who remain in *i* are given by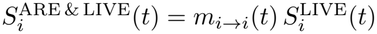.

The rate of change of the susceptible residents of *i* is obtained by integrating the force of infection (SI.1) over the spatial distribution of residents of *i* given by *m*_*i*→*j*_(*t*):

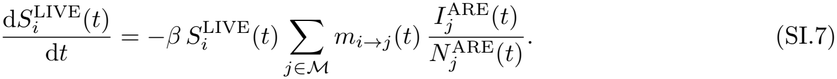

To rewrite this in LIVE quantities, we introduce the visitor-share weights

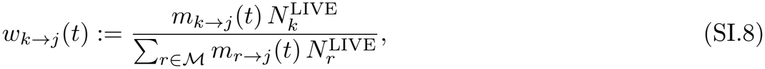

which is the probability that a random actor that currently is in municipality *j* lives in *k*. The two weights are the same mobility counts normalised in two ways: *m*_*k*→*j*_(*t*) is the number of residents of *k* present in *j* divided by all residents of *k*, whereas *w*_*k→j*_(*t*) = *M*_*k→j*_*(t)/ Σ*_*r∈ℳ*_*M*_*r→j*_*(t)* is that same number divided by all actors present in *j*. Substituting (SI.8) into the fraction of infectious actors that are in *j* yields

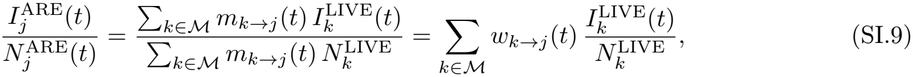

and substituting this into (SI.7) gives the mean-field equation we work with from here on:

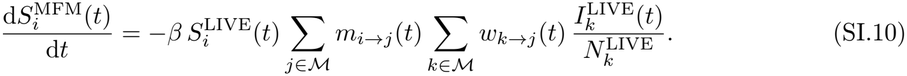

The right-hand side only involves LIVE compartments and the mobility matrix *m*. The same kind of derivation gives equations for the other SEIR transitions.

#### A.2. Three ways for residents and visitors to meet

Equation (SI.10) can be decomposed depending on whether *j = i* (the resident of *i* stayed home or went somewhere else) and whether *k* matches *j* (the infectious actor they meet is a resident or a visitor). We divide the sums on the right-hand side of (SI.10) into three parts as

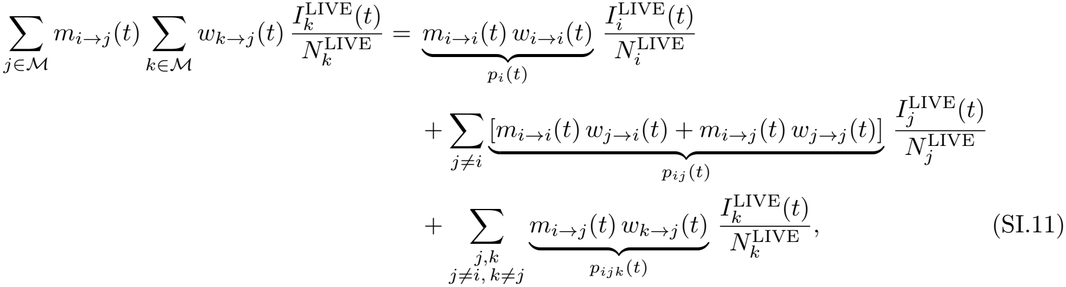

which leads to

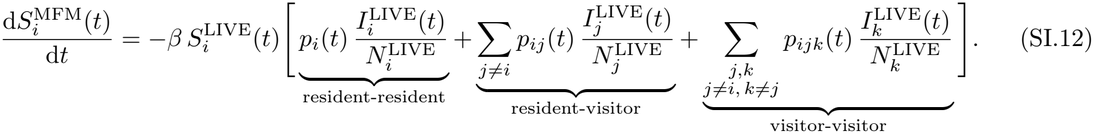

The three terms identify three distinct transmission routes for susceptible residents of municipality *i*: (i) through contacts with residents of *i* taking place in *i* (resident-resident contacts); (ii) through contacts with residents of *j* taking place in *i*, where the resident of *j* is the visitor, or in *j*, where the resident of *i* is the visitor (resident-visitor contacts); and (iii) through contacts with residents of *k≠j* taking place in a municipality *j*≠ *i*, where both are visitors (visitor-visitor contacts). Note here that *k* can be equal to *i*; i.e., municipality *j* can be visited simultaneously by susceptible and infectious individuals from *i*, where they can come in contact with each other.

#### A.3. The metapopulation model

For this derivation and all results in the main text and the SI, we use a classic MPM where only the resident-resident and the resident-visitor contacts are considered, using *p*_*i*_(*t*) and *p*_*ij*_(*t*) of (SI.12):

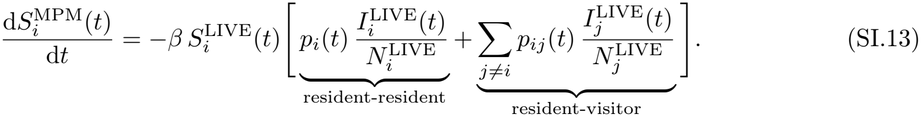

#### A.4. The actor-based model

Simulations were done with the following demographic and mobility details informed by empirical data. Each actor in the ABM belongs to one of 11 demographic groups *g* (see Tab. SI.1) and follows a per actor weekly schedule which tracks its hourly movements over the 355 municipalities of the Netherlands. For a breakdown of the model and simulation parameters of the three models in this study see Tab. SI.2.

**Table SI.1:** The 11 demographic groups and their attributes, from Tab. 1 of [1]. Time away is the average share of time not in the home municipality. Daytime and nighttime mixing give the mixing matrix that is used during the day and during the night. The last column is the number of actors in the ABM.

|  |  |  |  |  | National total | Time | Mixing |  | Actors |
|  | Group | Age (y) | Work | School | (share) | away | Day | Night | in the ABM |
|---|---|---|---|---|---|---|---|---|---|
| 1 | Pre-school children | 0–4 | – | – | 851 880 (4.9%) | 6% | Home | Home | 829 540 |
| 2 | Primary school children | 5–11 | – | Yes | 1 295 380 (7.5%) | 6% | School | Home | 1 260 390 |
| 3 | Secondary school children | 12–16 | – | Yes | 991 290 (5.7%) | 6% | School | Home | 963 570 |
| 4 | Students | 17–24 | – | Yes | 1 086 240 (6.2%) | 26% | School, work | Home | 1 062 380 |
| 5 | Non-studying adolescents | 17–24 | – | – | 632 530 (3.6%) | 26% | Work | Home | 616 480 |
| 6 | Middle-age working | 25–54 | Yes | – | 5 530 360 (31.8%) | 26% | Work | Home | 5 392 190 |
| 7 | Middle-age unemployed | 25–54 | – | – | 1 231 780 (7.1%) | 6% | Home | Home | 1 212 910 |
| 8 | Higher-age working | 55–67 | Yes | – | 1 623 040 (9.3%) | 26% | Work | Home | 1 578 320 |
| 9 | Higher-age unemployed | 55–67 | – | – | 1 109 170 (6.4%) | 6% | Home | Home | 1 083 360 |
| 10 | Elderly | 68–80 | – | – | 2 102 530 (12.2%) | 6% | Home | Home | 2 045 970 |
| 11 | Eldest | 80+ | – | – | 802 670 (4.6%) | 6% | Home | Home | 783 390 |

**Table SI.2:** Model and simulation parameters of the ABM, the MFM and the MPM.

| Parameter | Symbol | Value |
|---|---|---|
| Time step |  | 1 hour |
| Mobility schedule |  | 168 hours (one week) |
| Municipalities |  | 355 |
| Demographic groups |  | 11 (Tab. SI.1) |
| Actors |  | 16 828 500 |
| Index cases |  | 5 in the seed municipality, groups 4–7 |
| Threshold for drawn infections (MFM, MPM) | *K* | 1 |

The ABM used in this study follows the EBSTN framework, and is largely the same as the one used in earlier work [1, 2]. The demographic composition in the model follows population data of 2019 by age, occupation and municipality of Statistics Netherlands (CBS) [3]. For each actor a weekly travel schedule is built which governs the hourly movements. Hourly movements are sampled from Dirichlet distributions with gravity-model weights between the municipalities, with one set of weights for frequent trips to work or school and one for incidental trips [1]. The shares of students and working adults who travel to another municipality for school or work are calibrated to data from Refs. [4, 5], and time spent outside the home municipality was checked against Ref. [5]. The mixing matrices (home, work, school and other) are those of Ref. [6], applied by demographic group and location following Ref. [7]. The data and code of the ABM are archived in Ref. [8].

In the ABM, all actors who are present in the same municipality in the same hour mix within and between groups. There are four contexts within which actors can mix, each with its own mixing matrix: home, work, school and other [6, 7]; students have the sum of the work and the school matrix when at work or school. The context of an actor is set by the group, the hour and whether the actor is in the home municipality (Tab. SI.3). A susceptible actor of group *g*, resident of *i* and present in *j*, is infected in hour *t* with probability

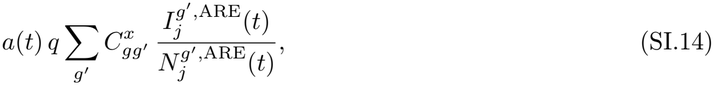

where

- *a*(*t*) is the daily activity cycle: the share of the contacts of a day that is made in hour *t*. It is zero between 23:00 and 06:00 and sums to one over the 24 hours (Tab. SI.4);
- *q=* 0.135 is the probability of infection per contact;
- *x* ∈ {home, work, school, other} is the context of the susceptible actor in hour *t* (Tab. SI.3);
- 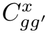is the mixing matrix of context *x*: the number of contacts per day of an actor of group *g* with actors of group *g*′;
- ^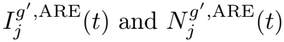^ are the numbers of infectious actors and of all actors of group *g*′ who are present in *j*.

The product of *q* and the sum over *g*′ is bounded at one before it is multiplied by *a*(*t*). The transmission rate *β* of the equations above is thus replaced by 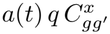

**Table SI.3:** Context of a susceptible actor, which sets the mixing matrix. Groups are numbered as in Tab. SI.1.

| Hours | Groups | In the home municipality | In another municipality |
|---|---|---|---|
| 18:00–09:00 | all | home | other |
| 09:00–18:00 | school children (2, 3) | school | school |
| 09:00–18:00 | students (4) | work and school | work and school |
| 09:00–18:00 | working groups (5, 6, 8) | work | work |
| 09:00–18:00 | other groups (1, 7, 9, 10, 11) | home | other |

**Table SI.4:** Daily activity cycle *a*(*t*): the share of the contacts of a day that is made in the hour starting at *h*:00. The awake fraction is the part of the hour in which actors make contacts; *a*(*t*) are the normalised awake fractions. *a*^ODE^(*t*) is the adapted activity cycle of the MFM and the MPM.

| Hour *h* | 0 | 1 | 2 | 3 | 4 | 5 | 6 | 7 | 8 | 9 | 10 | 11 |
|---|---|---|---|---|---|---|---|---|---|---|---|---|
| Awake fraction | 0 | 0 | 0 | 0 | 0 | 0 | 0.25 | 0.50 | 0.75 | 1 | 1 | 1 |
| *a*(*t*) | 0 | 0 | 0 | 0 | 0 | 0 | 0.0185 | 0.0370 | 0.0556 | 0.0741 | 0.0741 | 0.0741 |
| *a*<sup>ODE</sup>(*t*) | 0 | 0 | 0 | 0 | 0 | 0 | 0.0098 | 0.0202 | 0.0344 | 0.0920 | 0.0939 | 0.0951 |
| Hour *h* | 12 | 13 | 14 | 15 | 16 | 17 | 18 | 19 | 20 | 21 | 22 | 23 |
| Awake fraction | 1 | 1 | 1 | 1 | 1 | 1 | 1 | 0.80 | 0.60 | 0.40 | 0.20 | 0 |
| *a*(*t*) | 0.0741 | 0.0741 | 0.0741 | 0.0741 | 0.0741 | 0.0741 | 0.0741 | 0.0593 | 0.0444 | 0.0296 | 0.0148 | 0 |
| *a*<sup>ODE</sup>(*t*) | 0.0970 | 0.0930 | 0.0923 | 0.0913 | 0.0910 | 0.0906 | 0.0352 | 0.0265 | 0.0193 | 0.0124 | 0.0061 | 0 |

#### A.5 Building the ODE models from the ABM

##### Mobility

For the ODE models we build an aggregated mobility matrix from the per-actor weekly schedules in the ABM. We aggregate per demographic group. In other words, to find the mobility term at hour *t* for demographic group *g* from municipality *i* to municipality *j* we count the actors of group *g* who live in *i* and whose schedule places them in *j* in that hour. This count is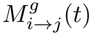, the number of residents of *i* in group *g* who are present in *j* at hour *t*, so that *m*_*i*→*j*_(*t*) gets replaced by 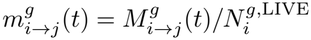 and *w*_*k*→*j*_(*t*) gets replaced by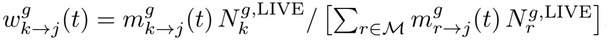, and the compartments are per municipality of residence and group. Each MFM and MPM run uses the mobility counts of the mobility used by an ABM run, and starts from the state of that ABM run at hour 0, i.e., from its numbers of susceptible, exposed, infectious and recovered actors per municipality of residence and group.

##### Mixing

The MFM and the MPM use only one mixing matrix *C*_*gg*_′, the average of the mixing matrices used in the ABM. Following the same steps as for (SI.10), per grou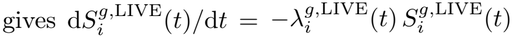, where the force of infection on the residents of *i* in group *g* is

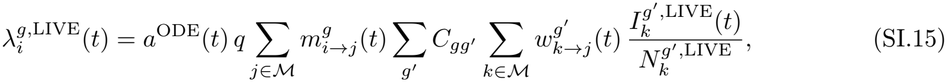

with *C*_*gg*_′ the aggregated mixing matrix. Here, an adapted daily activity cycle term *a*^ODE^(*t*) is used which corrects for the time-dependent context dependent mixing matrices used by the ABM, see Tab. SI.4. The share *m* carries the group of the susceptible actor and the share *w* that of the infectious actor, so that the three weights of (SI.11) are defined per pair of groups, e.g., 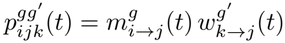. The MFM we simulate is (SI.15); the MPM we simulate is (SI.15) without the visitor-visitor terms, as in (SI.13).

##### Latent and infectious periods

In the ABM the latent and infectious period of each actor are drawn from exponential distributions with means 1*/σ=* 2.0 days and 1*/γ=* 5.0 days. In the MFM and the MPM this gives, for each municipality of residence and group,

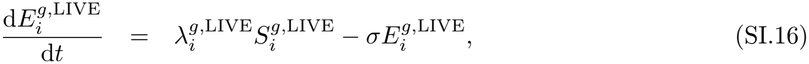

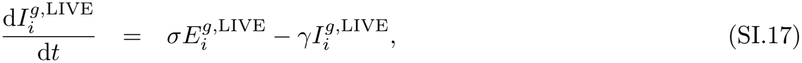

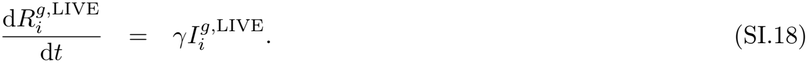

The mobility shares and the activity cycle change every hour, and we solve the equations in steps of one hour, as the ABM is simulated, with *σ=* 1*/*48 and *γ=* 1*/*120 per hour. The transmission parameters are listed in Tab. SI.5.

**Table SI.5:** Transmission parameters of the ABM, the MFM and the MPM.

| Parameter | Symbol | Value |
|---|---|---|
| Probability of infection per contact | *q* | 0.135 |
| Latent period (exponential), mean | 1/*σ* | 2.0 days |
| Infectious period (exponential), mean | 1/*γ* | 5.0 days |
| Susceptibility |  | equal for all groups |

##### New infections at small numbers

Because the MFM and MPM track fractions of actors, the infection pressure equivalent to one infectious actor in the ABM can reach every municipality within the first hour, in tiny amounts. These tiny fractions of exposed populations will quickly produce tiny fractions of infectious actors. This enables the epidemic to leapfrog and quickly spread across the country through finite size effects. To prevent this, we use a hybrid stochastic-deterministic model as in Ref. [9]. We set the threshold as *K=* 1 expected transition per municipality per hour. Let 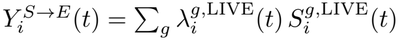 be the expected number of new infections among the residents of *i* in hour *t*. The number of new infections among the residents of *i* in group *g* is

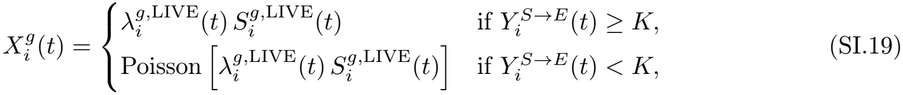

With 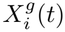 never larger than 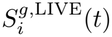 The transitions from exposed to infectious and from infectious to recovered are treated in the same way, with 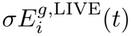 and 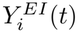 and with 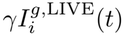and 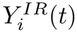.

### SI B: Larger fundamental units of space

The Netherlands is divided into 25 safety regions (veiligheidsregio’s), each a group of whole municipalities. To test the robustness of our conclusions we reproduced our results by using these safety regions instead of the municipalities. We sum the mobility counts and the states of the ABM runs at hour 0 over the municipalities of each region, and run the MFM and the MPM with regions in place of municipalities. The travel schedules in the ABM are unchanged, but actors mix with all actors present in the same region. The entropy is calculated over the 25 regions. Dividing the space in more coarse-grained spatial units does not bring the MPM significantly closer to the ABM as shown in Figs. SI.1 and SI.2. The MFM is close to ABM in both national averages and spatial spread.

**Figure SI.1:**
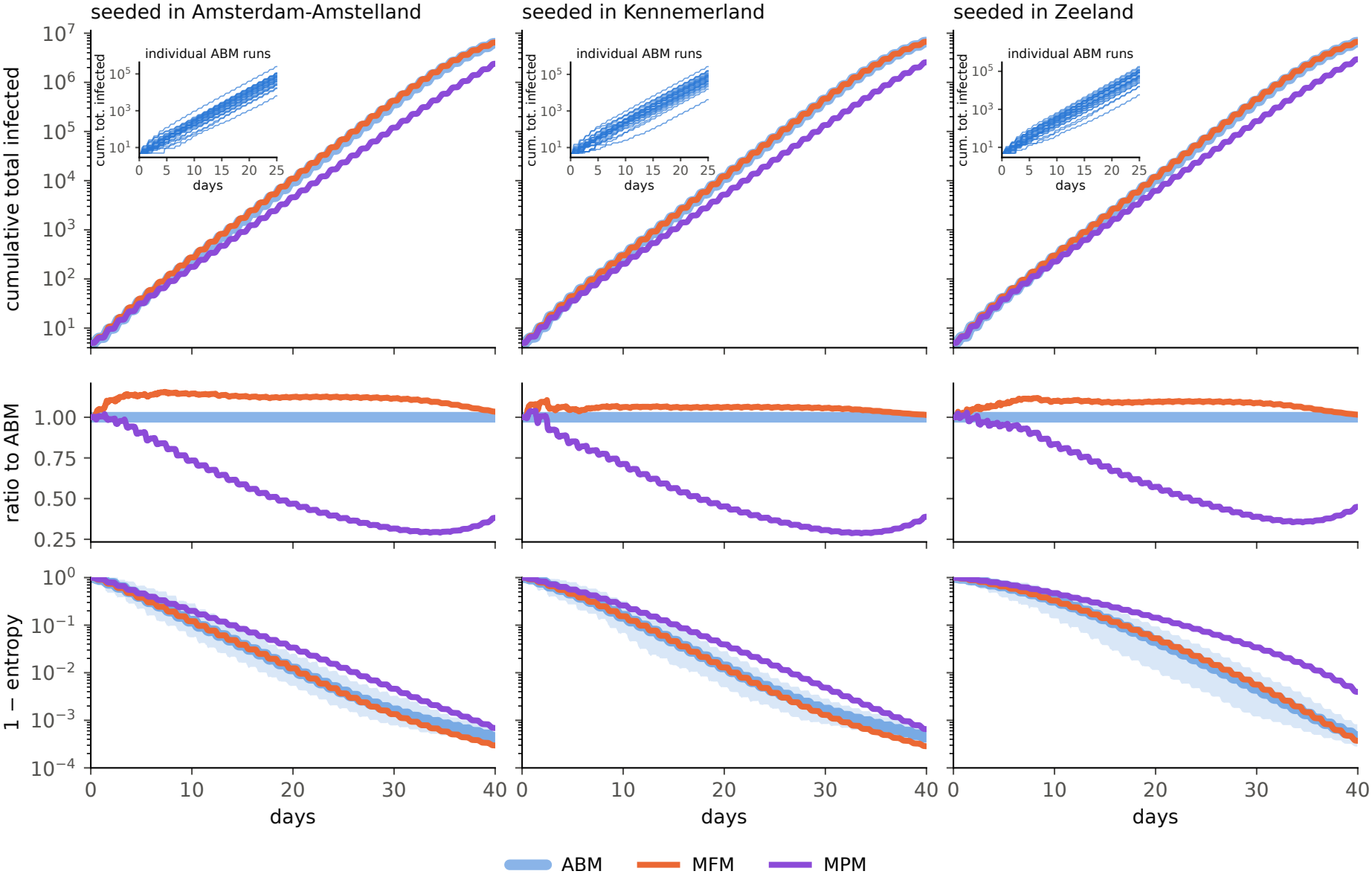
Epidemic growth and entropy in the ABM, MFM and MPM for safety regions. As Fig. 1 of the main text, with the MFM and the MPM on the 25 safety regions and the entropy calculated over the regions.

**Figure SI.2:**
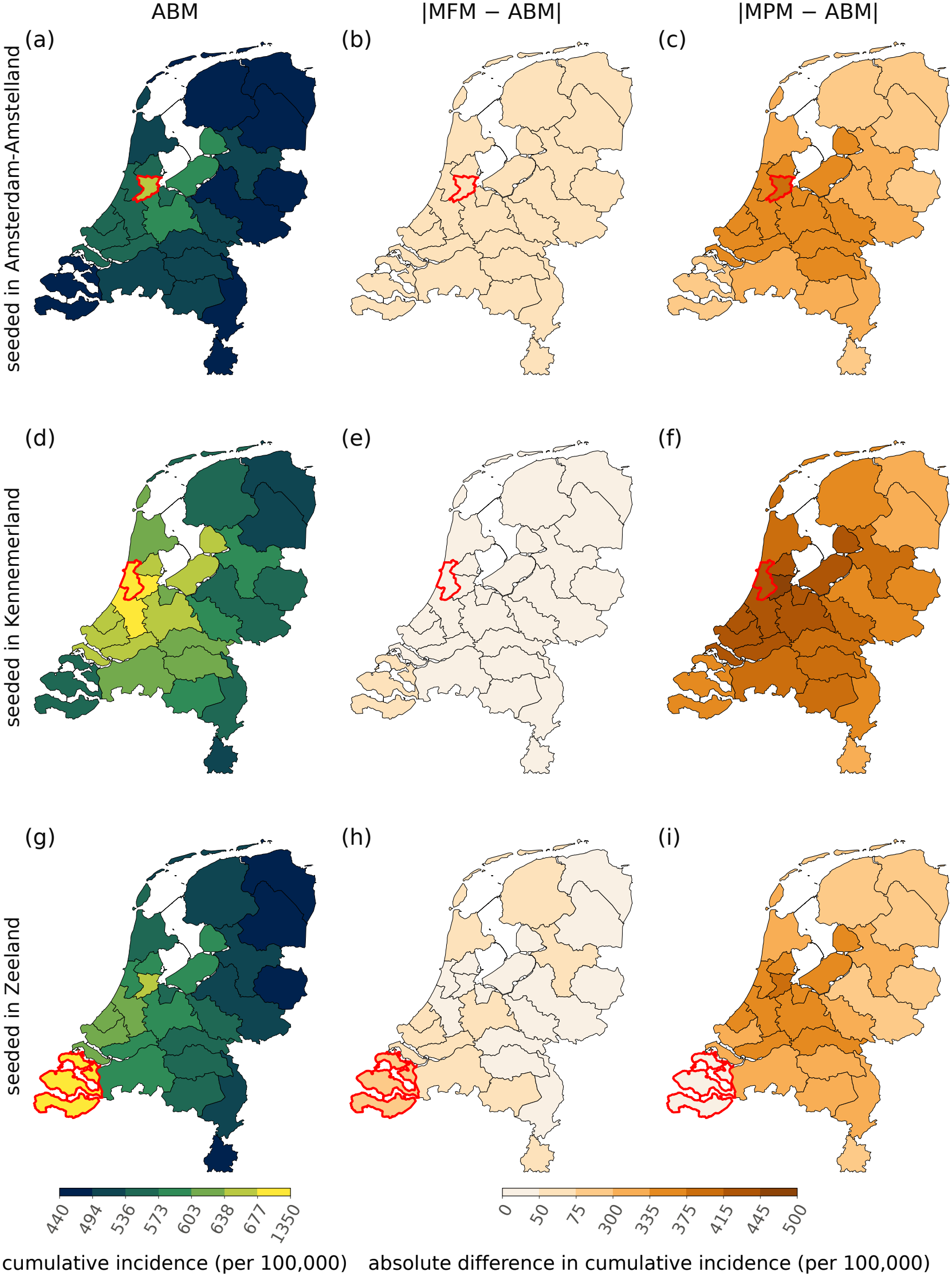
Differences of the MFM and MPM with the ABM in spatial spread of cumulative incidence on day 25 for safety regions. As Fig. 2 of the main text, per safety region, with the MFM and the MPM on the 25 safety regions.

### SI C: One demographic group

The models in the main text use population data to accurately reflect the demographic composition using 11 demographic groups. Here, we test the robustness of our conclusions in the case where the population is homogeneous, i.e., all actors belong to one demographic group. This affects both mobility and mixing. In the ABM the weekly schedules are sampled with one set of weights per municipality, the weighted average of the 11 groups per municipality. The MFM and the MPM use the aggregated mobility streams provided by aggregating over all schedules in the ABM as in section A.5. For the mixing, we took the average over all mixing matrices used over the course of a week in the original ABM per context (Tab. SI.3). The ODE models are context independent, so they average over the four contexts as well. Despite a clear loss of heterogeneity in general, the same conclusions can still be drawn from Figs. SI.3 and SI.4. National totals are lower in general, but the MFM still closely resembles the ABM, whereas the MPM is far off in both the total number of cases and the spatial spread.

**Figure SI.3:**
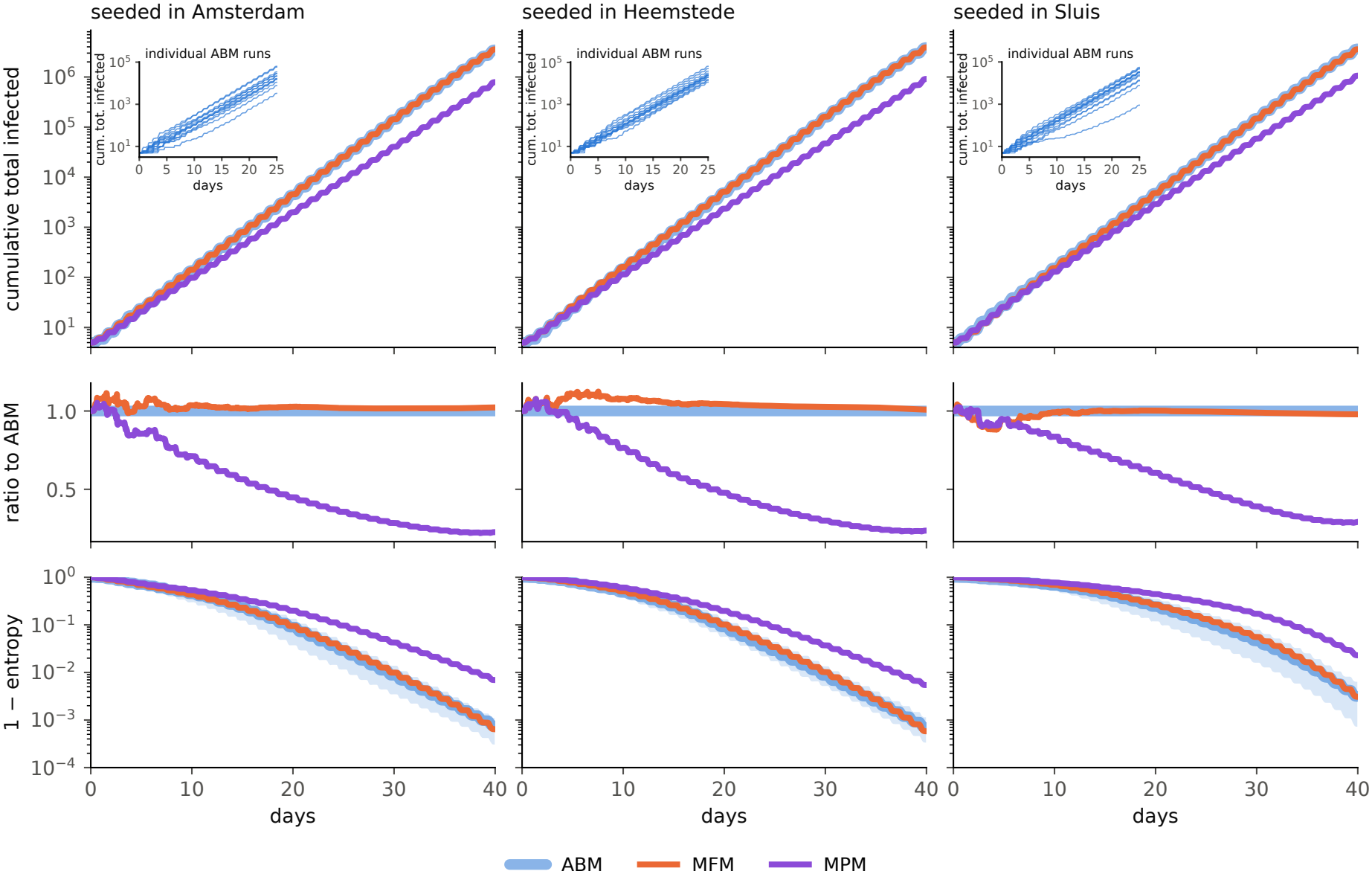
Epidemic growth and entropy in the ABM, MFM and MPM for one demographic group. As Fig. 1 of the main text, with a single demographic group for the mixing in the ABM, the MFM and the MPM.

**Figure SI.4:**
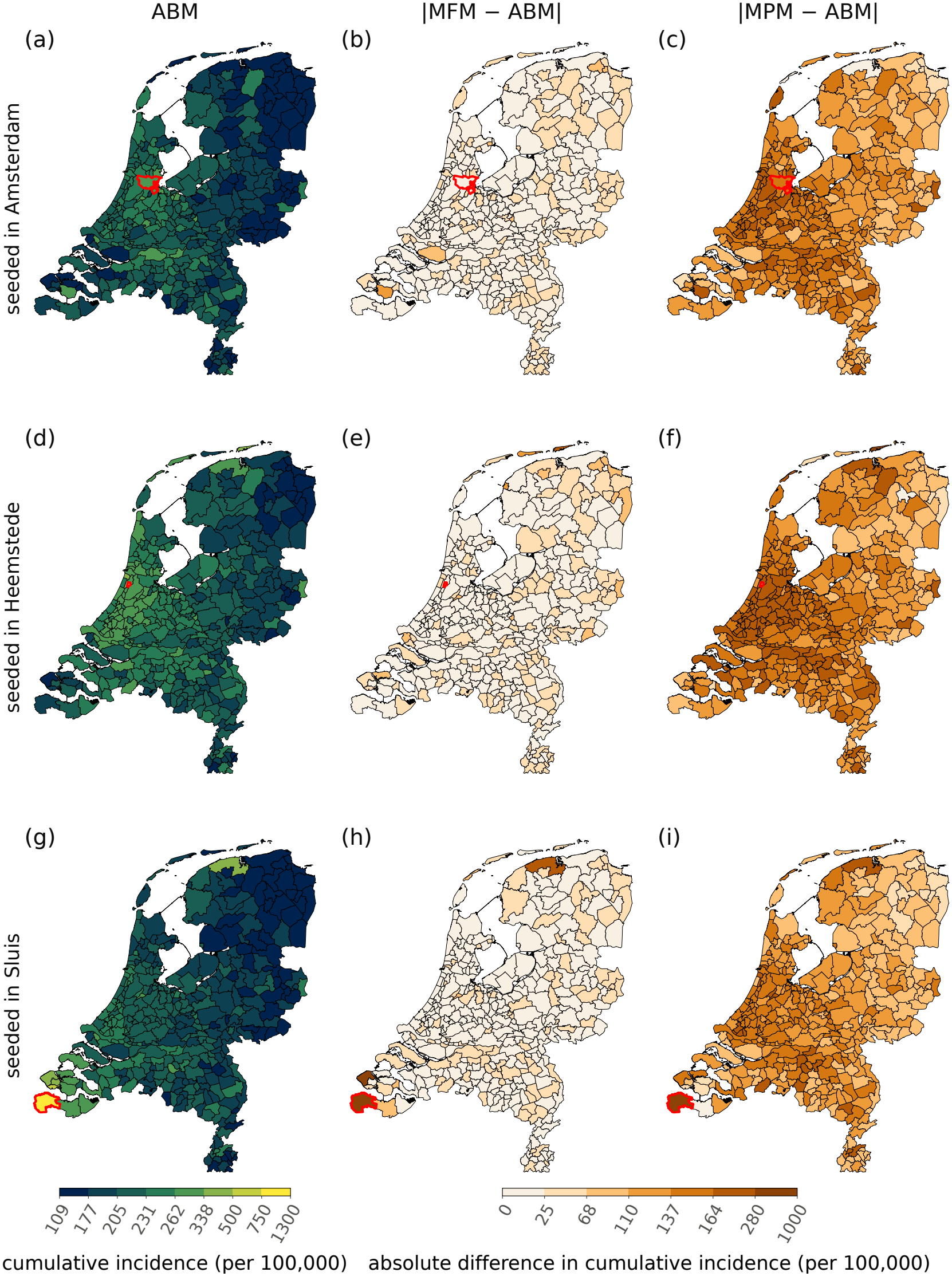
Differences of the MFM and MPM with the ABM in spatial spread of cumulative incidence on day 25 for one demographic group. As Fig. 2 of the main text, with a single demographic group for the mixing in the ABM, the MFM and the MPM.

### SI D: Rescaling contacts in the MPM

In the MPM described in the main text, fewer contacts are made than in the MFM since it misses the *p*_*ijk*_(*t*) term of Eq. (SI.12) in Eq. (SI.13). One could argue that this alone may make up the lower growth rate and slower spatial spreading that the MPM produces when compared with the ABM and the MFM. To test this argument, we built a contact-rescaled version of the MPM (we call it MPM*) by attributing all contacts in the *p*_*ijk*_(*t*) term in the MFM to the *p*_*ij*_(*t*) term of MPM by scalar multiplication. Reproduction of the results of the main text with MPM* included in Figs. SI.5 and SI.6 shows that rescaling allows MPM* to nearly reproduce the growth rate of the ABM in the first ~10 days before deviation from ABM becomes appreciable. Further, the spatial spread of MPM* — while being a lot closer to the ABM than the MPM — is still not close to the ABM as the MFM is, (shown by the entropy panels in Fig. SI.5 and the maps in Fig. SI.6).

**Figure SI.5:**
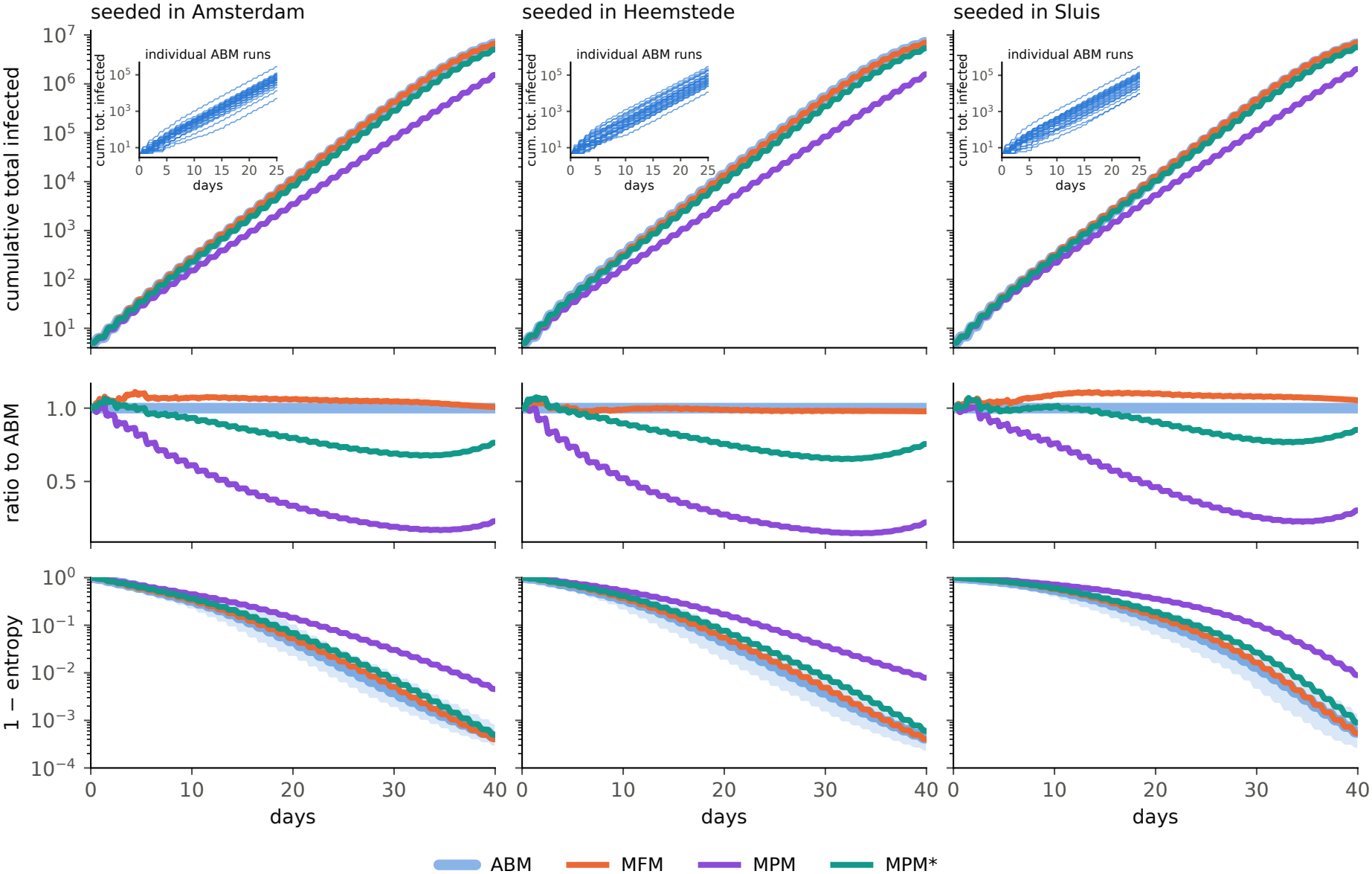
Epidemic growth and entropy in the ABM, MFM, MPM and contact-rescaled MPM (MPM*). This the same rendering as Fig. 1 of the main text.

**Figure SI.6:**
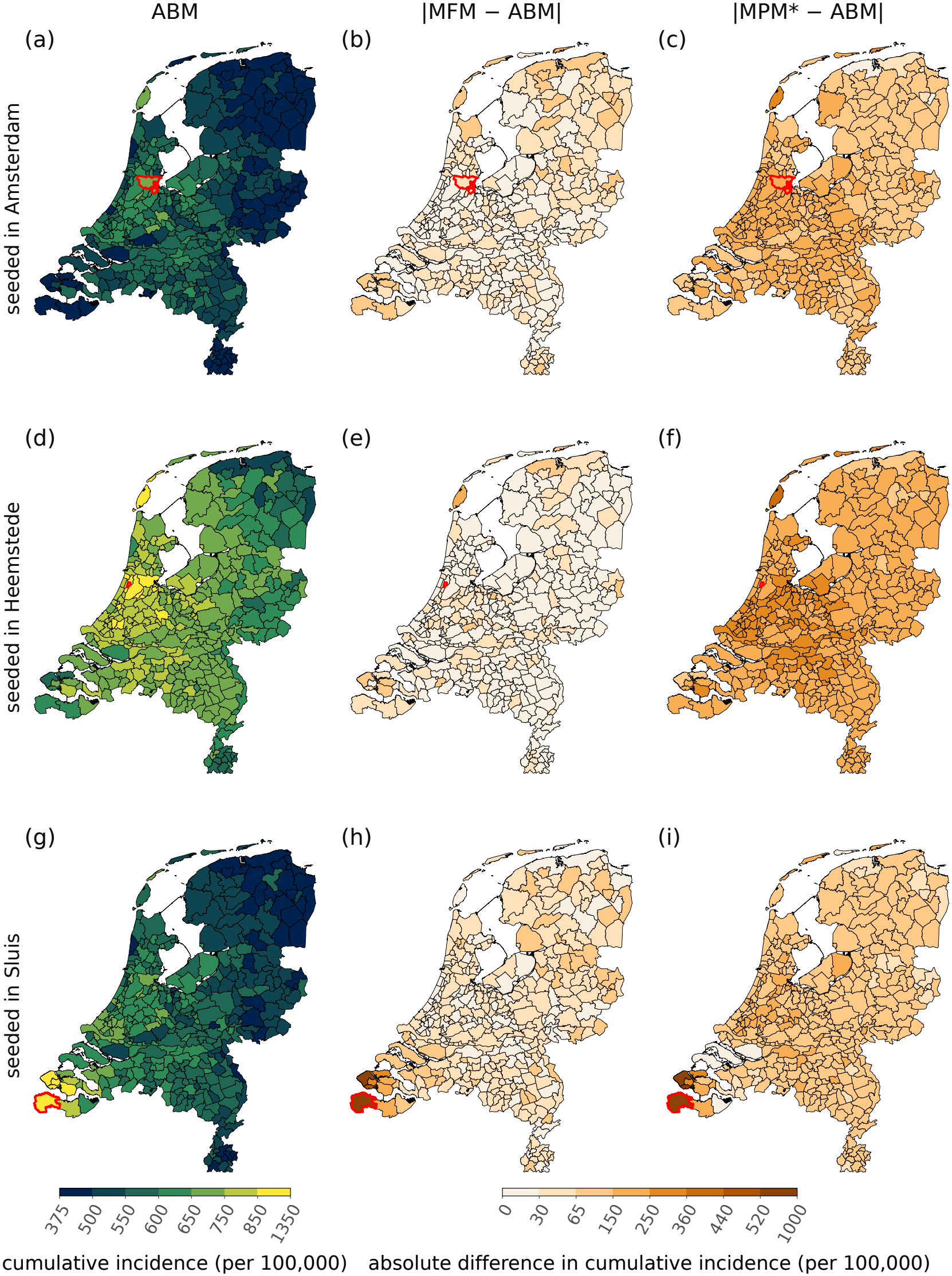
Differences of the MFM and rescaled MPM (MPM*) with the ABM in spatial spread of cumulative incidence on day 25. This the same rendering as Fig. 2 of the main text, with the rescaled MPM in place of the MPM itself.

